# Tourette syndrome and associated comorbidities: Phenomenology and associated risk factors

**DOI:** 10.64898/2026.12.11.26370207

**Authors:** Anthea A. Stylianakis, Emily Wall, Alicia Montgomery, Weng Tong Wu, Elizabeth A. Virakorn, Melissa K. Licari, Amanda Maxwell, Zachary Studniberg, Lulu Barker, Valsamma Eapen

## Abstract

**Introduction:** Tourette syndrome (TS) and other tic disorders frequently co-occur with neurodevelopmental, psychiatric and medical conditions that may contribute substantially to functional impairment and reduced quality of life. Common co-occurring conditions include attention-deficit/hyperactivity disorder (ADHD), obsessive-compulsive disorder (OCD), anxiety and depression, while autism spectrum traits, sleep problems and migraine/s have also been reported. Comparatively few studies have assessed multiple co-occurring conditions within a single framework, particularly in Australian children and adolescents. This study aims to characterise comorbidity profiles and associated demographic, developmental and clinical factors in children and adolescents with TS and other tic disorders.

**Methods and analysis:** This mixed-methods study will recruit Australian children and adolescents aged 4–18 years with a Chronic Tic Disorder and a suspected or previously identified co-occurring condition. Following online eligibility screening, participants and their parents/caregivers will complete questionnaires assessing demographic and clinical characteristics, tic symptoms, neurodevelopmental and mental health difficulties, and adverse and positive childhood experiences, as well as an inhibitory control task to help separate the direct neurocognitive profile of a Chronic Tic Disorder from that of comorbid conditions such as ADHD. Participants reaching the threshold for at least one co-occurring condition will be invited to a structured clinical interview using the Diagnostic Interview Schedule for Children, Adolescents and Parents (DISCAP) and Children’s Global Assessment Scale (CGAS). Additional diagnostic assessments may be administered where required. Participants may also be invited to provide a saliva sample for analysis of genes and inflammatory markers. The target outcome sample is approximately 250 parent/caregiver–child dyads. Latent profile analysis will be used to empirically derive comorbidity subgroups, followed by analyses of differences and associated factors across identified profiles.

**Ethics and dissemination:** Ethics approval has been obtained from the University of New South Wales Human Research Ethics Committee (HREC10272, approved 6/8/2026).

Findings will be disseminated through peer-reviewed publications and conference presentations.

**Article Summary:**

- The study uses a broad, multi-domain approach to assess neurodevelopmental, psychiatric and neurological co-occurring conditions in Australian children and adolescents with tic disorders.
- Survey responses will be followed up with a clinical interview to support the validity of diagnoses.
- Recruitment across a wide age range will enable examination of differences in comorbidity profiles.
- The study incorporates questionnaires, structured clinical interviews and an inhibitory control task, with additional diagnostic assessments where required.
- The duration and breadth of the assessment may contribute to participant fatigue and incomplete responses.

## Introduction

Tourette syndrome (TS) and other tic disorders are neurodevelopmental conditions characterised by sudden, repetitive movements or vocalisations known as tics. Symptoms typically develop before 10 years of age, with TS affecting approximately 1% of young people worldwide (1). Tics commonly follow a waxing and waning course and typically through the adolescent years. Although tics themselves may be disruptive, many individuals with TS experience comorbidities that contribute to impairment and reduced quality of life (2, 3).

TS is a complex disorder associated with variability in clinical presentation and a high occurrence of comorbid psychiatric disorders. The most common comorbidities are attention-deficit/hyperactivity disorder (ADHD), which has been reported in approximately 50-60% of cases, and obsessive-compulsive disorder (OCD), which co-occurs in approximately 30%– 50% of individuals with TS (4). Prevalence of sub diagnostic compulssive behaviours are reported to be even higher, with estimates around 70% (REF). ADHD generally develops before tic onset, whereas OCD symptoms occur around tic onset, and mood disorders emerging across a broader developmental period later (5-7). Other commonly reported co-existing conditions include anxiety, depression (8), sleep problems (9, 10), autism spectrum traits (11), specific learning disorder (12), and migraines (13). Beyond differences in their timing, previous findings suggest that comorbidities in TS may occur in patterns associated with clinical and familial characteristics. For example, one study found that OCD and parental ADHD were associated with other psychiatric conditions, including mood, anxiety and disruptive behaviour disorders, while ADHD in children with TS was associated with additional disruptive behaviour and anxiety disorders (14). Greater tic severity was also associated with a higher number of comorbidities other than ADHD and OCD, such as mood, anxiety and disruptive behaviour disorders, consistent with previous findings linking tic severity and non-OCD anxiety disorders (14). These findings suggest that examining patterns of co-occurring conditions and their associated characteristics may provide information beyond that obtained by considering individual comorbidities in isolation as has been suggested in our recent review examining some of the transdiagnostic characteristics (15).

Coupled with tics, these comorbidities have been shown to substantially affect an individual’s daily living, self-esteem, education, social functioning, mental health and quality of life (16, 17). Comorbidities such as ADHD and OCD (18, 19) may further affect school performance, participation in valued activities and interpersonal relationships (8), and have been associated with greater tic duration and impact on daily life (20). Psychological symptoms have also been shown to be among the most important determinants of overall quality of life (21). Despite their frequency and impact, comorbidities may be under-recognised or misdiagnosed, potentially contributing to delayed intervention, fragmented care or management focused primarily on tic symptoms. This highlights the importance of understanding the breadth, severity and combinations of comorbidities for improving clinical assessment and management.

Much of the existing understanding of comorbidity in TS has centred on ADHD and OCD and has frequently involved clinic-based samples (22). Comparatively few studies have comprehensively assessed multiple comorbidities within a single framework (14, 23), particularly in Australian cohorts. Consequently, the broader range, frequency and clinical characteristics of other co-existing conditions, as well as the factors associated with different comorbidity profiles, remain less well characterised. A broader examination of multiple co-existing conditions and their associated clinical and developmental factors may therefore improve our understanding of the heterogeneity of TS.

Our study will use a broad, multi-domain assessment followed by structured clinical assessment to characterise neurodevelopmental, psychiatric and neurological comorbidities in children and adolescents with tic disorders. Recruitment across ages 4–18 years will enable examination of differences in comorbidity profiles across developmental stages. The study will also examine patterns according to age at tic onset, sex and family history. Understanding comorbidities in TS and tic disorders will not only inform clinical assessment and early identification but also guide the design of integrated interventions that address the full range of challenges faced by this group rather than individual diagnostic conditions. It will also provide much-needed Australian data to inform policy, service provision, and future research.

### Aims and objectives

The primary aim of this study is to investigate the range, frequency, and characteristics of comorbidities occurring in individuals with Tourette syndrome (TS) and other tic disorders, with a focus on neurodevelopmental, psychiatric and neurological conditions, including ADHD, OCD, autism spectrum traits, anxiety and depression.

The study will characterise patterns of co-occurring conditions across different age groups and examine how these profiles vary by developmental stage, age at tic onset, sex and family history. It will also assess symptom severity and the impact of comorbidities on daily functioning, wellbeing and quality of life. By systematically evaluating comorbidities in Tourette’s and related tic disorders, this study aims to improve our understanding of the overlapping conditions that commonly affect this population, and guide earlier identification and more targeted supports.

## Method

### Participants

Participants will be children and adolescents aged 4–18 years and their parent(s)/caregiver(s). Participants must live in Australia and have a diagnosed tic disorder, or current or past tics based on parent or self-report. Participants must also have a suspected or previously identified co-occurring condition, such as ADHD, OCD, anxiety, depression, autism traits, sleep difficulties or migraine/s, have sufficient English to complete the questionnaires and interviews, and be able to participate in the informed consent process.

Participants will be excluded if they do not have current or past tics, or have severe intellectual or communication difficulties that prevent meaningful participation in the questionnaires or interview, for example individuals with a documented history of moderate-to severe intellectual disability (IQ < 70) or cognitive mpairment of sufficient severity to prevent comprehension of study instructions, completion of questionnaires or answering clinical assessment questions that are essential for participation in the study.

Participants will be recruited through flyers and advertisements via Tourette’s Australia and the UNSW Tic Clinic social media platforms and support networks. Recruitment information will also be shared with professionals within the UNSW Tic Clinic clinician registry. Recruitment materials will direct any interested individuals to contact the UNSW Tic Clinic.

### Study design

This study will use a mixed-methods design. The study will involve online screening and questionnaires (phase 1), followed by a structured clinical interview for eligible participants who have at least one comorbidity (phase 2). Children and adolescents will also be invited to provide a saliva sample for storage, for the purpose of future genetic studies involving whole exome sequencing, and future inflammatory biomarker studies.

In phase 1, participants will complete an online eligibility screener with their parent/caregiver. This will take approximately 5–10 minutes and will determine eligibility for the study based on the following: whether the child is between the ages of 4-18 years old, whether the child resides in Australia, whether they present with tics and/or have been diagnosed with a tic disorders, and in addition to tics, does the child’s parent, health professional or reducators have other concerns about the child’s development For participants aged 4–14 years, the parent/caregiver will be the primary person completing the online screening and structured clinical interview on behalf of the child, with the child present and providing input as appropriate to their age and cognitive capacity. Participants aged 15 years and older will complete the online screening and structured clinical interview in conjunction with their parent/caregiver.

Those who are deemed eligible based on the online eligibility screener and/or their parent/caregiver will then complete online questionnaires and measures through REDCap. The survey and measures will take approximately 90–120 minutes and will collect demographic and clinical background information, including age, gender, family history and education.

Tic symptoms will be assessed using the Parent Tic Questionnaire (24). The transdiagnostic Neurodevelopment Assessment Scale (NAS) (25) will assess a broad range of neurodevelopmental and mental health difficulties. Where participants are identified as being at risk on the NAS, corresponding validated measures will be administered. These include the ADHD Rating Scale-5 for ADHD (26), the Children’s Obsessional Compulsive Inventory-Revised Self-Report (ChOCI-R-S) for OCD (27), and the Autism Spectrum Quotient—Child and Adolescent Version and Social Communication Questionnaire for Autism Spectrum Traits (28). Brief Adverse Childhood Experiences (ACEs) (29) and Positive Childhood Experiences (PCEs) questionnaires, particularly the Pediatrics adverse childhood experiences and related life events screener (PEARLS) will also be administered. Trajectories of head circumference will be explored as a proxy for volumetric brain growth patterns. Participants or their parents/caregivers will be asked to provide previous head circumference measurements, where available, including measurements recorded in the child’s Personal Health Record. To explore inhibitory control profiles among participants in this study, children will also complete the STOP-IT stop-signal task, an inhibitory control measure taking approximately 7.5 minutes (30).

In phase 2, participants who, based on the questionnaires administered in phase 1, have at least one comorbid condition will be invited to complete a structured clinical interview via telehealth with a trained researcher with a background in psychology or medicine. The interview will take approximately 60 minutes and will comprise of the Diagnostic Interview Schedule for Children, Adolescents and Parents (DISCAP) (31), the Children’s Global Assessment Scale (CGAS) (32), the Yale Global Tic Severity Scale (YGTSS) (33) and the Children’s Yale-Brown Obsessive Compulsive Scale (CY-BOCS) (34). The interview will confirm the diagnostic status for comorbidities, including whether DSM-5 criteria or subclinical criteria are met.

If diagnostic confidence is not achieved based on the DISCAP alone, additional assessments may be administered.

All participants will receive a research assessment report. If the online interview is not completed, the report will summarise the online survey. If the DISCAP and/or further diagnostic measures indicate sufficient information to diagnose a disorder, this will be included in the report. In some cases, the report will include recommendations for ongoing management, reflecting current international guidelines for neurodevelopmental disorders. Participants will be instructed to follow up with their general practitioner for referral for further assessment and treatment services.

Children and adolescents will also be invited to provide a saliva sample following the questionnaires/interview. Samples will be collected using Oragene kits, either in clinic or mailed to participants with instructions.

### Consent and assent

All participants younger than 18 years will require parent/guardian consent through the Caregiver Parent Participant Information Statement and Consent Form. Children aged 4– 14 years will also provide assent, with parent support as needed. Prior to completing the questionnaires and interview, assent will be obtained through REDCap. Where required, the parent may read the assent form to the child and verbal assent may be provided by the child or young person.

Participants aged 15–17 years will complete the Participant Information Statement and Consent Form and provide self-consent in addition to parent/guardian consent. Participants aged 18 years will provide self-consent and will not require parent consent.

The consent forms include information about the screener, questionnaires, clinical interview and optional saliva sample. Participants may also provide optional consent for data sharing across related studies.

### Sample size and data analysis

Data will be analysed using standard statistical software R (35). Descriptive statistics will be used to summarise demographic characteristics, tic features, and the prevalence of neurodevelopmental, psychiatric and neurological comorbidities identified through questionnaires and clinical interviews. Scores will be calculated according to published scoring instructions for each instrument. The following scores are available for each instrument: Parent Tic Questionnaire: motor and vocal severity subscale and total tic severity score (24); ADHD-Rating Scale 5: inattention, hyperactivity-impulsivity subscales and total symptom score (26); ChOCI-R-S: compulsion symptoms, compulsion impairment, obsession symptoms, obsession impairment, total symptoms, total impairment scores (27); AQ-Child: subscale scores-social skills, attention switching, attention to detail, communication and imagination, and total score (36); SCQ: total score (37); CGAS: global functioning score (38); YGTSS: total motor tic score, total phonic tic score, total tic score, overall impairment rating and global severity scores (33); CY-BOCS: obsession subtotal, compulsion subtotal and total score (35); ACEs/PCEs: cumulative score (29-31). DISCAP-5 results will be analysed as the presence of a diagnosis (or features of a diangosis) with disorder-specific severity ratings (33), and NAS results will be scored by domains-Cognitive, Language, Motor, Social-Emotional, and Adaptive Behaviour (25).

Patterns of co-occurring conditions will be examined across age groups, sex, age at tic onset and family history using cross-tabulations and exploratory profile analyses.

Associations between comorbidities, symptom severity and functional outcomes will be explored using correlation, group comparison and regression analyses, as appropriate.

The required sample size was determined based on the planned covariate analyses of subgroups empirically derived using latent profile analysis (LPA). Given that subgroup membership is not known a priori and group sizes are expected to be unequal, the study will be powered for a multi-group comparison using analysis of variance (ANOVA). Assuming up to four subgroups, a two-sided alpha of 0.05 and 80% power to detect a moderate effect size (Cohen’s *f*=0.25), an estimated total sample of approximately 180–200 participants (parent/caregiver–child dyads) with complete outcome data is required. To account for potential imbalance in subgroup sizes, the target recruitment for the outcome sample is increased to approximately 250 participants. This sample size is consistent with prior subgrouping studies in the context of neurodevelopment (39) and is expected to provide adequate power to detect clinically meaningful differences between groups, while recognising the exploratory nature of analyses based on data-driven subgroup classification.

#### Patient and public involvement

Input from the UNSW Tic Clinic Consumer Steering Committee will be sought for input into strategic direction throughout the study and during the analysis and interpretation of this work, to aid with understanding and dissemination of results.

## Discussion

This study will examine co-occurring neurodevelopmental, psychiatric and neurological conditions in Australian children and adolescents with tic disorders. The combination of broad questionnaire assessment and structured clinical evaluation will enable identification and characterisation of multiple co-occurring difficulties within a single study. . Structured clinical interviews will follow questionnaire screening for eligible participants, with additional diagnostic measures administered where required, supporting the validity of diagnoses and allowing more detailed characterisation of identified comorbidities.

Latent profile analysis will be used to identify comorbidity profiles, with subsequent analyses examining demographic, developmental and clinical factors associated with these profiles. This will allow patterns of co-occurring conditions to be examined alongside factors including age at tic onset, sex and family history. Inclusion of participants aged 4–18 years will also enable examination of differences across developmental stages of preschool (0-5), early childhood (6-12), adolescence (13 -17) . Together, these approaches will provide a broad characterisation of comorbidity profiles in Australian children and adolescents with tic disorders.

Several limitations should be considered. Questionnaire data may be affected by under-reporting or over-reporting of symptoms. As progression to structured clinical assessment is informed by questionnaire screening, participants whose symptoms are under-reported may not progress to further assessment. The duration and breadth of the questionnaires may also result in time burden or fatigue, which may contribute to incomplete responses or attrition. To reduce participant burden and distress, participants may skip questions they do not wish to answer or withdraw at any point without penalty, and interviews may be paused or stopped if distress occurs. Counselling and mental health helplines will also be available should they be required.

Currently, diagnostic assessments for tic disorders do not routinely assess for common comorbid neurodevelopmental conditions, despite the significant number of young people who present with tics as well as comorbidities, and whose quality of life is significantly impacted by these comorbidities (4). In this context, our findings may contribute to improved understanding of co-occurring conditions in children and adolescents with tic disorders and inform approaches to earlier identification and more effective clinical pathways.

## Data Availability

N/A - Protocol paper

## Data statement

Data sharing not applicable as no datasets have been generated or analysed for this protocol.

## Author Contribution

Anthea A. Stylianakis: Conceptualization, Methodology, Writing – original draft, Writing – review & editing, Project administration; Emily Wall: Writing – original draft, Writing – review & editing; Alicia Montgomery: Conceptualization, Methodology, Writing – review & editing, Project administration; Weng Tong Wu: Writing-original draft; Elizabeth A. Virakorn: Writing – original draft, Writing – review & editing; Melissa K. Licari: Conceptualization, Methodology, Writing-review & editing; Amanda Maxwell: Conceptualization, Methodology, Writing – review & editing, Project administration; Zachary Studniberg: Project administration; Lulu Barker: Writing – review & editing; Valsamma Eapen: Conceptualization, Methodology, Supervision, Funding acquisition, Writing – review & editing.

